# Accurate imputation of a clinically relevant haptoglobin structural variant from existing whole genome sequencing and array data

**DOI:** 10.64898/2026.12.07.26369869

**Authors:** Lauren M. Spor, Emily K. Mewborn, Lacey W. Heinsberg, Samantha L. Manna, Hong Cheng, Ranjan Deka, Take Naseri, Stephen T. McGarvey, Erin E. Kershaw, Satupa‘itea Viali, Nicola L. Hawley, Daniel E. Weeks, Jenna C. Carlson, Ryan L. Minster

## Abstract

Individuals with type 2 diabetes (T2D) and two copies of a duplication in the haptoglobin gene (*HP)* have higher odds of cardiovascular events which may be mitigated by vitamin E. However, vitamin E supplementation might be harmful for individuals without these risk factors. Given the high burden of T2D in Samoans, the low cost of vitamin E, and the clinical relevance, we assessed the frequency of the at-risk genotype in Samoans.

Using a 1000 Genomes *HP* reference panel, we imputed the *HP* structural variant (SV) into 1,285 Samoans twice: with array and whole genome sequencing (WGS) data. Afterward, we validated 99 Samoan samples, added them to the reference panel, then used the new panel to impute the SV into 3,020 Samoans. Ultimately, we estimate that 1 in 5 Samoans with T2D have the at-risk *HP* genotype.

We demonstrate high imputation accuracy for the *HP* SV when using a WGS scaffold (96/99 samples), regardless of genetic similarity to the reference panel, and remarkable accuracy in both the WGS (99/99) and array (93/99) scaffolds when Samoans were represented in the panel. These results suggest the broader utility for imputation in other cohorts with WGS, enabling further study of this clinically relevant variant.

## Introduction

Haptoglobin (Hp), encoded by the gene *HP*, reduces oxidative stress by removing free hemoglobin (Hb) from circulation (Asleh et al., 2005). Hp efficiency is affected by a common 1.7 kilobase (kb) structural variant (SV) — *Hp*^1^ versus *Hp*^2^ — where *Hp*^2^ contains a duplication of exons 3 to 4, resulting in a second complement control protein (CCP) domain in its α-chain (Andersen et al., 2017; Boettger et al., 2016; Levy et al., 2010). Individuals with the *Hp*^1^/*Hp*^1^ genotype only form Hp dimers, whereas individuals with the *Hp*^2^/*Hp*^2^ genotype only form circular oligomers due to the extra CCP domain; heterozygotes form a mix of dimers, circular oligomers, and linear oligomers (Andersen et al., 2017). Both variant types maintain a high binding affinity to free Hb, but larger multimers may be less effective at accessing the extravascular space to bind to Hb, so free Hb may stay in circulation longer, causing more oxidative stress (MacKellar & Vigerust, 2016; Melamed-Frank et al., 2001). Less common copy numbers in *HP* include *Hp* Johnson, a triplication of exons 3 and 4 that likely results in even larger oligomers, and *Hp*^del^, a deletion encompassing the entire *HP* gene, resulting in no Hp production (Ko et al., 2013; Koda et al., 1998; Oliviero et al., 1985; Soejima & Koda, 2024).

Individuals with diabetes have high levels of oxidative stress (Caturano et al., 2023). A meta-analysis of *HP* genotypes and cardiovascular outcomes among people with type 1 or type 2 diabetes found that diabetics with the *Hp*^2^/*Hp*^2^ genotype had 44% higher odds of cardiovascular (CV) events (heart attack, stroke, heart failure, and need for revascularization) than diabetics with a non-*Hp*^2^/*Hp*^2^ genotype (Asleh et al., 2018). Supplementation with vitamin E, an antioxidant, provided a protective effect in people with diabetes and the *Hp*^2^/*Hp*^2^ genotype, mitigating the odds of CV events by 34% and lowering the odds of cardiovascular death by 53%, perhaps due to reduced oxidative stress (Asleh et al., 2018). However, in diabetics with a non-*Hp*^2^/*Hp*^2^ genotype, vitamin E supplementation increased the odds of CV events compared to the placebo group, although the results were not statistically significant (Asleh et al., 2018). Of note, only three randomized clinical trials were included in the meta-analysis, and all of them were retrospectively analyzed to examine *HP* genotypes (Asleh et al., 2018). Despite its potential, vitamin E supplementation has not been widely adopted into clinical practice, as more research is needed to assess its clinical actionability.

In addition to CV events, the *HP* SV is also associated with type 2 diabetes (T2D) and some lipid traits. For example, the *Hp*^2^ allele is associated with an increase in total cholesterol and low-density lipoprotein cholesterol compared to the *Hp*^1^ allele, both of which contribute to cardiovascular disease (Boettger et al., 2016; Zheng et al., 2017). Studies in East Asians and Europeans have documented increased odds of T2D in individuals with the *Hp*^2^/*Hp*^2^ genotype, with odds ratios of 1.441 (95% CI = 1.143-1.817, *p* = 2 × 10^-3^) and 1.49 (95% CI =1.18-1.86, *p* = 6.59 × 10^-4^), respectively, using recessive models (Adams et al., 2013; Shi et al., 2012). Conversely, a study in a Brazilian population found no significant association between *Hp*^2^/*Hp*^2^ and T2D when using a recessive model but found that individuals with at least one *Hp*^2^ allele had lower odds of T2D when using a dominant model (OR = 0.320, 95% CI = 0.118-0.839, *p* = 0.010), although they did not adjust for any covariates (Rodrigues et al., 2019).

Despite the SV’s potential role in precision medicine, it can be difficult to genotype, inherently limiting it from broad-scale inclusion in genetic research. Because of its size, it cannot be genotyped directly with an array or short-read whole genome sequencing, nor are there single nucleotide variants (SNV) in high linkage disequilibrium (LD) with the SV to use as a tag SNV (Boettger et al., 2016). Copy number variant (CNV) arrays may also fail to capture the *HP* SV due to the high homology (90%) between *HP* and *HPR* (haptoglobin related protein) which is 2.2 kb downstream of *HP* (Boettger et al., 2016). Since the SV forms distinct multimers depending upon one’s genotype, haptoglobin genotypes were historically inferred using gel electrophoresis (Ko et al., 2013). However, gel electrophoresis requires special equipment and it cannot distinguish between acquired versus genetic anhaptoglobinemia (Ko et al., 2013). Conventional polymerase chain reaction (PCR) requires multiple sets of primers and can require tedious postamplification processes to distinguish between *Hp*^1^, *Hp*^2^, and *Hp*^del^ (Ko et al., 2013). Real-time PCR with TaqMan probes may be used to efficiently genotype *HP*, but the primers depend on detecting the duplication junction in *Hp*^2^, and so *Hp*^1^ must be inferred indirectly (Soejima & Koda, 2008). Similarly, droplet-based digital PCR (ddPCR) can detect *Hp*^2^ directly and infer *Hp*^1^ indirectly (Boettger et al., 2016).

There have been few studies assessing haptoglobin in Samoans, despite their high burden of diabetes (∼26%) and the low cost of vitamin E (Lin et al., 2017). In 1960, Douglas and Staveley phenotyped haptoglobin in 80 Samoans using gel electrophoresis, reporting an *Hp*^2^ allele frequency (AF) of 0.41 (Douglas & Staveley, 1960). Two decades later, Booth et al. reported a similar *Hp*^2^ AF of 0.45 in a study of 77 Samoans residing in New Zealand who did not have any known non-Samoan ancestry (Booth et al., 1977). Consequently, we sought to quantify the *Hp*^2^/*Hp*^2^ genotype frequency in Samoans with more modern technology and a larger sample size.

Using short-read whole genome sequencing (WGS) data, we previously attempted to call the *HP* SV in 1,285 Samoans by applying a structural variant caller, GATK-SV (Collins et al., 2020; Spor et al., 2026). Using GATK-SV, we could not distinguish between *Hp*^1^, *Hp*^2^, and *Hp* Johnson, but we identified one participant carrying the *Hp*^del^ allele, which we calculated to be 26.8 kb long in hg38. *Hp*^del^ is a deletion spanning the promoter region of *HP* through intron 4 of *HPR* downstream and has thus far only been reported in East and Southeast Asian populations, with a frequency between 0.9% to 4.0% in East Asians and 1.0% to 2.0% in Southeast Asians (Ko et al., 2013; Koda et al., 1998; Soejima & Koda, 2024). When we previously imputed SVs genome-wide, no other individuals in this Samoan cohort were imputed with the *Hp*^del^ allele.

In light of the *HP* SV genotyping challenges, imputation allows for more scalable study of the most prevalent *HP* variants, *Hp*^1^ and *Hp*^2^. Using droplet-digital PCR, Boettger et al. genotyped the *HP* SV in 373 participants from the 1000 Genomes Project (1000G) (Auton et al., 2015; Boettger et al., 2016). Next, they created haptoglobin reference panels, performed a series of leave-one-out tests, and ultimately demonstrated high imputation accuracy in both Europeans (r^2^ = 0.94) and Africans (r^2^ = 0.92) (Auton et al., 2015; Boettger et al., 2016). Boettger et al.’s *HP* reference panels have been used to impute the *HP* SV with high accuracy in European, African, and Chinese populations (Kerchberger et al., 2019; Willen et al., 2020; Zheng et al., 2017). As such, imputation holds an untapped potential to study haptoglobin genotypes in existing large-scale genomic data.

To quantify the *Hp*^2^/*Hp*^2^ genotype frequency in Samoans, a population with a high burden of T2D, we (1) imputed the *HP* SV in a sample of 1,285 Samoans with both WGS and array genotypes using a 1000G reference panel; (2) validated the *HP* genotypes in a subset of 99 Samoans; (3) created an updated *HP* reference panel with the 99 validated Samoans and performed leave-one-out testing to assess imputation quality; (4) imputed the *HP* SV in a sample of 3,020 Samoans and estimated the *Hp*^2^ AF in Samoans; and (5) conducted association testing for diabetes, fasting glucose, and lipid traits in over 2,800 Samoans.

## Methods

Figure 1 depicts a flow chart of our methodology.

**Figure 1:**
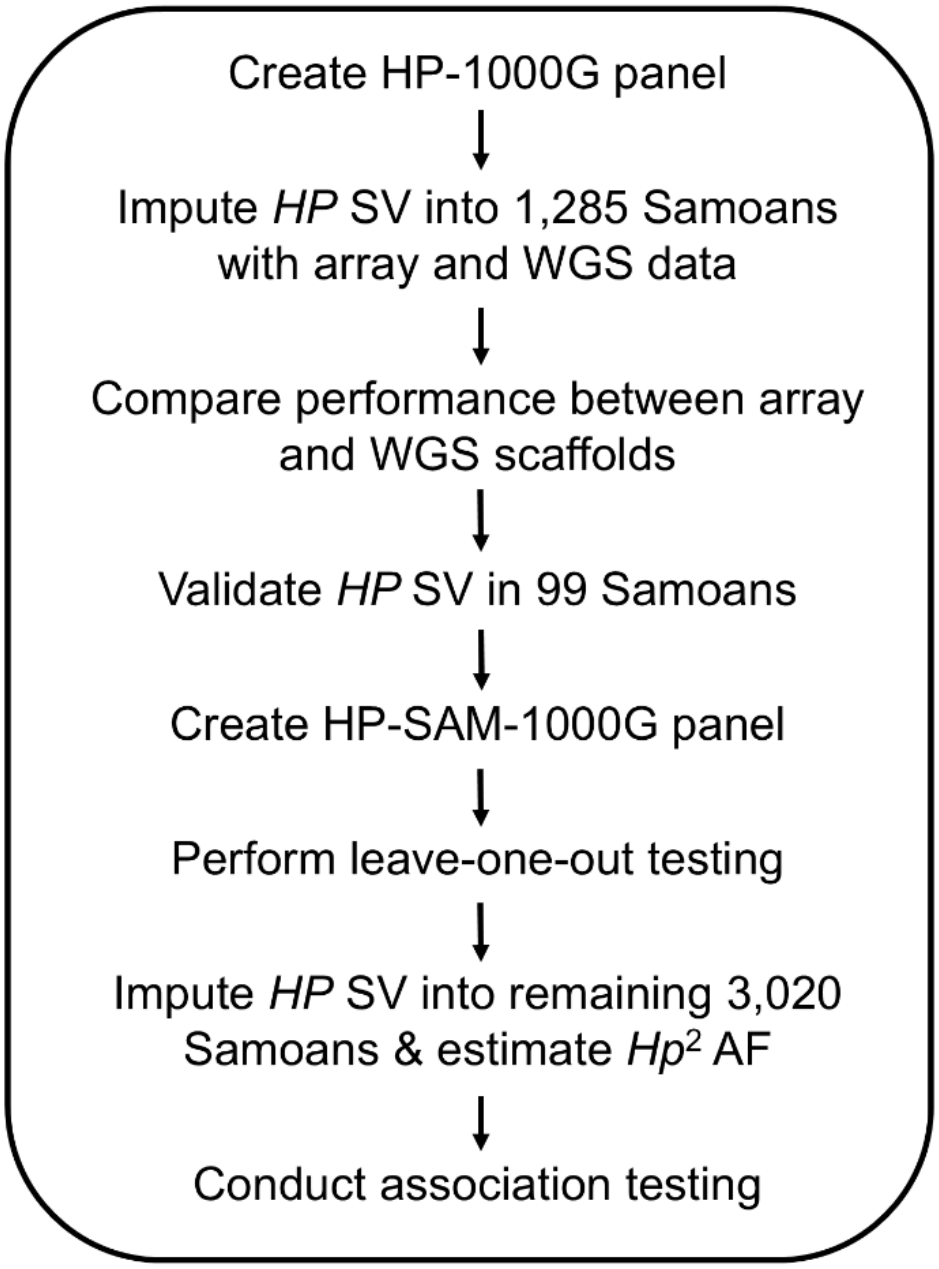
Methodology flow chart. SV = structural variant; WGS = whole genome sequencing; AF = allele frequency

### Samoan Participants and Data Collection

In 2010, we recruited 3,504 participants from Samoa to participate in cardiometabolic and obesity research. Participants were recruited across 33 villages and ranged from 24.5 to 65 years old. They reported Samoan ancestry by having four Samoan grandparents. Comprehensive details about sample selection and representativeness are available in Hawley et al., 2014.

Research protocols, informed consents, and secondary analyses were approved by the Samoan Ministry of Health and the Institutional Review Boards of Brown University, the University of Cincinnati, and the University of Pittsburgh (Hawley et al., 2014). All participants were informed about study procedures, risks and benefits, and plans for the use and sharing of genomic data verbally in Samoan by trained research staff before obtaining their written consent for participation.

Whole blood samples were collected after a 10-hour overnight fast. Quantification of lipid traits was conducted using Roche reagents on a Roche Double Modular P Analytics automated analyzer (Hawley et al., 2014). Fasting glucose levels were determined using a Hitachi 917 Clinical Chemistry auto-analyzer, which uses a glucose hexokinase method (Bergmeyer et al., 1974; Peterson & Young, 1968). Participants were classified as having T2D if they met at least one of the following criteria: reported a diagnosis of diabetes, reported taking diabetes medication, or had a fasting glucose measurement of ≥ 126 mg/dL.

We genotyped 3,119 participants using the Affymetrix 6.0 array, then converted variant coordinates from hg19 to hg38 (Carlson et al., 2026). Using INFOSTIP rankings, we selected 1,285 of the most representative participants for sequencing as part of the Trans-Omics in Precision Medicine (TOPMed) WGS Program (Gusev et al., 2012; Taliun et al., 2021). Thus, this cohort is composed of 1,285 Samoan participants with WGS and array data and an additional 1,834 participants with only array data, and all variant coordinates are in hg38. Since we could not call the most common variations of the *HP* SV (*Hp*^1^ versus *Hp*^2^) using GATK-SV, a structural variant caller, and since it is difficult to genotype directly, we sought to impute the *HP* SV using a publicly available reference panel (Collins et al., 2020).

### HP-1000G Reference Panel

We identified one source containing a publicly available *HP* reference panel. Using ddPCR, Boettger et al. genotyped the *HP* SV in 373 individuals from the 1000 Genomes Project (1000G), of which 274 participants were labeled European and 99 were labeled African, and created distinct reference panels based on these population labels (Auton et al., 2015; Boettger et al., 2016). They further classified the SV into subtypes based on a small polymorphism in the duplicated region which changes two amino acids and determines electrophoretic mobility, a historical classification with no known functional impact (Boettger et al., 2016). The reference panels were available in hg19 as Beagle v3 (.bgl) genotype files and were unphased (Boettger et al., 2016).

Before imputing the *HP* SV, we created our own 1000G *HP* reference panel using the *HP* SV genotyped in the 1000G participants by Boettger et al. For genome build compatibility, and to reduce the risk of misalignment or unmapped variants that can occur with genome coordinate conversion, we used WGS data available through TOPMed in hg38 for mutual 1000G participants and extracted only the *HP* SV from the Boettger et al. panels (Auton et al., 2015; Boettger et al., 2016; Taliun et al., 2021). Of the 373 participants in the Boettger et al. panels, 366 also had WGS available through TOPMed (269 European and 97 African). After extracting the *HP* SV from the Boettger et al. panels, we merged the two population groups together and formatted the variant in the variant call format file as follows: we collapsed the variant as either *Hp*^1^ or *Hp*^2^ to simplify imputation, removing subtypes for the electrophoretic mobility polymorphism that does not have a known functional impact (Boettger et al., 2016). Because *Hp*^2^ contains a duplication of *HP* exons 3 and 4, we labeled *Hp*^1^ as the reference allele and *Hp*^2^ as the alternate allele, even though the MANE transcript is *Hp*^2^. We chose a start position of chr16:72057479 in hg38, which is near the beginning of *HP* intron 4.

For the 366 mutual 1000G participants, we pulled SNVs within 500 kb of the *HP* start and stop codons (chr16:71554505-72561055) from the TOPMed WGS data, dropped SNVs that were monomorphic in the sample, then merged the *HP* SV from the Boettger et al. data (Auton et al., 2015; Boettger et al., 2016; Taliun et al., 2021). We then phased the newly created reference panel with Eagle v2.4.1 and compressed it with Minimac v4.1.6 (Das et al., 2016; Loh et al., 2016). This updated panel will hereafter be referred to as the HP-1000G reference panel.

### Imputation with the HP-1000G Reference Panel

To assess the HP-1000G panel’s suitability for imputing the *HP* SV into the entire cohort of 3,119 Samoans, we imputed a subset of 1,285 Samoans twice: once with their array data as the scaffold and again with their WGS data as the scaffold. Afterward, we compared concordance.

To create the array scaffold, we extracted all typed variants from the Affymetrix array between chr16:71554505-72561055 for the subset of 1,285 Samoans. Then, we used Genotype Harmonizer v1.4.28 to harmonize the array variants with the HP-1000G panel, dropping any variants that could not be harmonized with the panel (Deelen et al., 2014). Since PLINK v1.9 converts the alleles to major/minor rather than reference/alternate, we used BCFtools +fixref with hg38 fasta files from the UCSC Genome Browser to swap alleles back to reference/alternate as needed (Danecek et al., 2021; Perez et al., 2025; Purcell et al., 2007). We then phased the scaffold using Eagle v2.4.1 and imputed the panel’s variants using Minimac v4.1.6 (Das et al., 2016; Loh et al., 2016).

When creating the WGS scaffold, we once again extracted all SNVs between chr16:71554505-72561055 for the subset of 1,285 Samoans. Since both sets of data were cleaned by and extracted from TOPMed, the scaffold was already harmonized with the panel. Because the Samoan sample was 3.5 times larger than the HP-1000G reference panel, we phased the Samoan WGS data using its own population structure, using Eagle v2.4.1 (Loh et al., 2016). We imputed the *HP* SV with Minimac v4.1.6 (Das et al., 2016).

Subsequently, we compared the *Hp*^2^ allele frequencies between the two imputation results and assessed concordance using BCFtools gtcheck (Danecek et al., 2021).

### Validation

We selected 99 of the 1,285 samples with WGS and array data for *HP* validation testing through Boston Heart Diagnostics, an external CAP/CLIA-certified laboratory, which uses TaqMan PCR to call the common *Hp*^1^ and *Hp*^2^ variants (*Haptoglobin Genotype Test*). At the time of testing, Boston Heart Diagnostics’ assay was not designed to detect the *Hp*^del^ or *Hp* Johnson alleles.

We used the following criteria to exclude samples from validation: *Hp*^del^ carrier status (since it was not identifiable with Boston Heart Diagnostics’ TaqMan PCR primers), pregnancy, and insufficient remaining DNA. We then used previously-generated INFOSTIP rankings to pick the 99 most representative samples (Gusev et al., 2012). We estimated that genotyping 99 samples would be sufficient for high-quality imputation based on our prior work and based on HP-1000G predicted genotype distributions (Carlson et al., 2026).

For *HP* genotyping, we sent 500 ng of extracted DNA, which had been stored at −80°C, for each of the 99 selected participants to Boston Heart Diagnostics. All 99 samples were placed on a single plate, as well as nine negative controls and six positive controls (two of each genotype). Upon receiving the results, we compared the typed genotypes to the imputed genotypes from both scaffolds. We assessed accuracy through the proportion of correctly imputed genotypes as well as positive predictive value (PPV), negative predictive value (NPV), sensitivity, and specificity of *Hp*^1^/*Hp*^1^ and *Hp*^1^/*Hp*^2^ compared to *Hp*^2^/*Hp*^2^.

### HP-SAM-1000G Reference Panel

To improve local haplotype matching, we updated the HP-1000G panel to include the 99 *HP*-typed Samoans, creating what we hereafter refer to as the HP-SAM-1000G panel. After merging the Samoans with the 1000G participants, we once again removed SNVs that were monomorphic in the combined sample. Then, we used Eagle v2.4.1 to phase the new panel and compressed it with Minimac v4.1.6 (Das et al., 2016; Loh et al., 2016).

### Leave-One-Out Testing

To assess imputation accuracy for the updated HP-SAM-1000G panel, we performed leave-one-out (LOO) testing for each of the 99 typed Samoans. One at a time, we removed a single participant from the HP-SAM-1000G panel, dropping any SNVs rendered monomorphic by their removal, phased the LOO panel with Eagle v2.4.1, and compressed it with Minimac v4.1.6 (Das et al., 2016; Loh et al., 2016). Then, we created two new scaffolds — one with WGS data and the other with array data — which only contained the selected participant. Consistent with our prior methods, for the array scaffold, we selected SNVs within chr16:71554505-72561055, harmonized the data with Genotype Harmonizer v1.4.28, applied BCFtools +fixref, phased it with Eagle v2.4.1 (using the HP-SAM-1000G panel as the reference), then imputed variants using Minimac v4.1.6 (Danecek et al., 2021; Das et al., 2016; Deelen et al., 2014; Loh et al., 2016; Perez et al., 2025; Purcell et al., 2007). When creating the WGS scaffold, we extracted SNVs in the same region for the same participant, phased the data with Eagle v2.4.1 (using the HP-SAM-1000G panel as the reference), then imputed variants using Minimac v4.1.6 (Das et al., 2016; Loh et al., 2016). After running LOO testing for each of the 99 Samoans, we extracted their imputed *HP* genotype from each scaffold, then compared the results to the typed genotypes.

### Imputation with the HP-SAM-1000G Reference Panel

Since WGS provides a more thorough scaffold than the array, we imputed the remaining 3,020 Samoan participants using WGS if available (*n* = 1,186) and array if not (*n* = 1,834). Scaffold creation and imputation were the same as described previously for array and WGS, respectively. Afterward, we performed the Haldane Exact test to assess whether the imputed genotypes were in Hardy-Weinberg equilibrium (Graffelman, 2015).

### Association Testing

Given prior evidence linking *Hp*^2^/*Hp*^2^ with increased odds of cardiovascular events and increased dyslipidemia in individuals with diabetes, we performed association testing between imputed haptoglobin genotypes and cardiometabolic traits available in our cohort, including T2D, total cholesterol, high-density lipoprotein cholesterol (HDL-C), low-density lipoprotein cholesterol (LDL-C), and triglycerides. Since T2D is diagnosed based on hyperglycemia, we also performed association testing for fasting glucose. We did not have data on cardiovascular events such as myocardial infarction or stroke.

Models for each trait are described as follows. Participants who were pregnant or carrying the *Hp*^del^ allele were excluded from all association testing, as well as any participants with missing data for the given trait. Individuals who reported taking diabetes medication were excluded from the fasting glucose model, as the medication could impact their fasting serum levels. For T2D, we used a generalized linear mixed model, GMMAT::glmmkin(), using the restricted maximum likelihood method (Chen et al., 2016). For quantitative traits, we used a linear mixed effects model, coxme::lmekin(), with the maximum likelihood method (Therneau, 2015). We ran additive and recessive models for each trait: additive models used the imputed haptoglobin dosage, whereas recessive models used the discrete genotypes assigned by Minimac v4.1.6 (Das et al., 2016). In the recessive model, imputed dosages ≥ 1.5 were coded as 1 and imputed dosages ˂ 1.5 were coded as 0. All models were adjusted for age (centered based on the participants in each given model), age^2^, sex, sex × age, sex × age^2^, four principal components, and the random effects of kinship. We ran additional models adjusting for body mass index (BMI) across all traits, and since our linear regression models assume normality, we also performed iterations where the quantitative traits were inverse-normalized. Since the triglyceride measurements were heavily right-skewed, we log-transformed the triglyceride values for all triglyceride association testing prior to inverse normalization. Each regression analysis comprised between 2,649 to 2,889 participants. We applied a Bonferroni correction for each trait, so the statistical significance threshold was set to 0.00625 for quantitative traits and 0.0125 for T2D.

## Results

### HP-1000G Reference Panel

TOPMed genotyped 336,361 SNVs within the *HP* region of chr16:71554505-72561055, but we dropped 325,755 SNVs because they were monomorphic in the sample of 366 participants with *HP* genotypes. In total, the reference panel included 10,607 variants: 10,606 SNVs and the *HP* SV. Within the HP-1000G panel, the European *Hp*^2^ AF was 0.62, the African *Hp*^2^ AF was 0.41, and the overall *Hp*^2^ AF was 0.57.

### Imputation with the HP-1000G Reference Panel

The Affymetrix array contained 208 SNVs in the selected *HP* region (chr16:71554505-72561055), and we dropped 5 variants that could not be harmonized with the HP-1000G panel. In total, only 2% of variants in the HP-1000G panel were harmonized in the array scaffold. Because of the low number of typed variants, 94 participants had extremely low heterozygosity (0 to 1 heterozygous SNVs), rendering phasing uninformative for this subset of participants. The imputed Samoan *Hp*^2^ AF was 0.63, the allele count (AC) was 1,618 and the r^2^ was 0.66.

In contrast, the WGS scaffold comprised 336,361 SNVs in the *HP* region (chr16:71554505-72561055), including all 10,606 SNVs in the HP-1000G panel but without the *HP* SV. For the same subset of 1,285 Samoans, using the WGS scaffold, the imputed *Hp*^2^ AF was 0.42, AC was 1,078 and r^2^ was 0.94.

Imputation accuracy was high overall: across 10,606 SNVs in 1,285 Samoans, 98% of the SNVs imputed using the array scaffold were concordant with their WGS genotypes. Despite this, only 56.3% (*n* = 724) of the imputed *HP* SV genotypes were concordant between the WGS scaffold and array scaffold.

### Validation

For the sample of 99 Samoans who had *HP* validation testing with TaqMan PCR through Boston Heart Diagnostics, 13 Samoans were homozygous for *Hp*^2^ and the *Hp*^2^ AF in the sample was 0.34.

Imputation was highly accurate when using the WGS scaffold with the HP-1000G panel: 96 out of 99 tested genotypes (97.0%) were imputed correctly. The three individuals with mismatched imputed versus typed genotypes each involved a single-allele miscall (Table S1). When grouping *Hp*^1^/*Hp*^1^ and *Hp*^1^/*Hp*^2^ genotypes together, compared to *Hp*^2^/*Hp*^2^, the PPV, NPV, sensitivity, and specificity were all 100%.

In contrast, imputation was unsatisfactory when using the array scaffold with the HP-1000G panel: only 54 out of 99 genotypes (54.5%) were imputed correctly. The *Hp*^2^ allele frequency was greatly overestimated with this scaffold: 21 participants were incorrectly imputed as *Hp*^2^ homozygotes and an additional 21 *Hp*^1^ homozygotes were incorrectly imputed as heterozygotes (Table S1). Despite the over-imputation of *Hp*^2^, three *Hp*^2^ homozygotes were incorrectly imputed as heterozygotes (Table S1). Comparing *Hp*^1^/*Hp*^1^ and *Hp*^1^/*Hp*^2^ genotypes to *Hp*^2^/*Hp*^2^ genotypes, the PPV was 32%, NPV was 96%, sensitivity was 77%, and specificity was 76%.

### Leave-One-Out Testing

As detailed above, we created the HP-SAM-1000G panel by combining 99 Samoans with 366 participants from 1000G who had *HP* genotyping and WGS. This panel contained a total of 11,761 polymorphic variants in the *HP* region, of which 1,154 SNVs (9.8%) were uniquely polymorphic in Samoans and were not included in the HP-1000G panel.

During 99 iterations of LOO testing, we correctly imputed 100% of *HP* genotypes when using the HP-SAM-1000G panel with the WGS scaffold. Additionally, 93 out of 99 participants (93.9%) were correctly imputed using the array scaffold with the HP-SAM-1000G panel, a 72% increase in accuracy compared to the HP-1000G panel, which correctly imputed 54 out of 99 participants (54.5%). The six inaccurately imputed genotypes only involved a single allele miscall, of which three *Hp*^2^ homozygotes were imputed as heterozygotes regardless of the reference panel used (Table S1).

### Imputation with the HP-SAM-1000G Reference Panel

Using the HP-SAM-1000G panel, the *HP* SV was imputed with very high quality with both the WGS and array scaffolds (r^2^ of 0.998 and 0.977, respectively) (Table 1). The participant carrying an *Hp*^del^ allele did not have any *Hp*^2^ alleles imputed and can thus be inferred to have an *Hp*^del^/*Hp*^1^ genotype. Excluding the *Hp*^del^ carrier, the *HP* SV did not show a significant deviation from Hardy-Weinberg equilibrium when using the Haldane Exact test (*p*-value = 0.68).

**Table 1:**
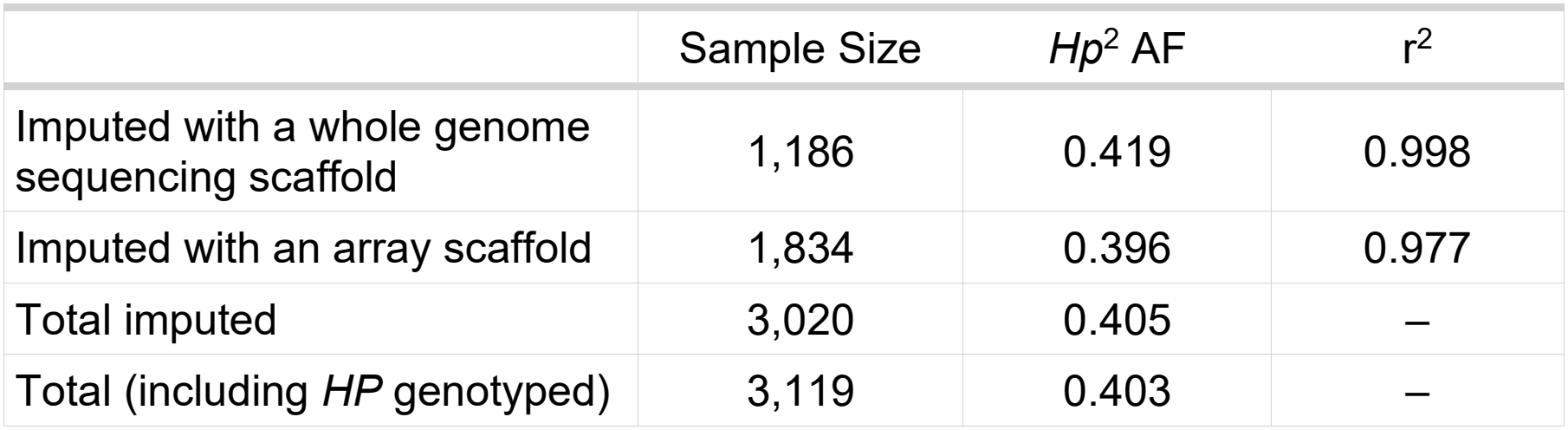
*Hp*^2^ allele frequencies (AF) in Samoans, based on imputation using the HP-SAM-1000G panel and direct *HP* genotyping of 99 individuals.

|  | Sample Size | *Hp*<sup>2</sup> AF | r<sup>2</sup> |
|---|---|---|---|
| Imputed with a whole genome sequencing scaffold | 1,186 | 0.419 | 0.998 |
| Imputed with an array scaffold | 1,834 | 0.396 | 0.977 |
| Total imputed | 3,020 | 0.405 | – |
| Total (including *HP* genotyped) | 3,119 | 0.403 | – |

Of the individuals with an imputed *Hp*^2^/*Hp*^2^ genotype, 20% had T2D (Table 2).

**Table 2:** Haptoglobin genotype frequencies in 3,119 Samoans, imputed using the HP-SAM-1000G panel and direct *HP* genotyping of 99 individuals.

|  | *n* | *Hp*<sup>1</sup>/*Hp*<sup>1</sup> | *Hp*<sup>1</sup>/*Hp*<sup>2</sup> | *Hp*<sup>2</sup>/*Hp*<sup>2</sup> | *Hp*<sup>del</sup>/*Hp*<sup>1</sup> |
|---|---|---|---|---|---|
| Total Samoans | 3,119 | 1,118 | 1,489 | 511 | 1 |
| Genotype frequency |  | 35.84% | 47.74% | 16.38% | 0.03% |
| Known T2D status | 2,890 | 1,033 | 1,380 | 476 | 1 |
| T2D cases | 483 | 150 | 236 | 97 | 0 |
| T2D case frequency | 17% | 15% | 17% | 20% | 0% |

T2D = type 2 diabetes
*Hp* Johnson was not assessed in this study.

Similarly, 20% of individuals with T2D had an imputed *Hp*^2^/*Hp*^2^ genotype (Table 2).

### Association Testing

Table 3 summarizes the mean and standard deviation of the quantitative traits and covariates assessed in this study, split by imputed genotype and aggregated among 2,889 participants, comprising 1,162 males and 1,727 females. The individual carrying the *Hp*^del^ allele was excluded from these analyses.

**Table 3:** Summary of quantitative traits and covariates (mean ± standard deviation) by imputed *HP* genotype.

| Trait / Covariate | *Hp*<sup>1</sup>/*Hp*<sup>1</sup> | *Hp*<sup>1</sup>/*Hp*<sup>2</sup> | *Hp*<sup>2</sup>/*Hp*<sup>2</sup> | Total |
|---|---|---|---|---|
| Age (years) | 45.10 ± 11.10 | 45.57 ± 11.31 | 44.43 ± 11.28 | 45.22 ± 11.23 |
| Body mass index (kg/m<sup>2</sup>) | 33.34 ± 6.44 | 33.60 ± 6.75 | 33.32 ± 6.77 | 33.46 ± 6.64 |
| Glucose (mg/dL) | 97.95 ± 43.95 | 100.15 ± 44.03 | 99.51 ± 40.32 | 99.25 ± 43.43 |
| HDL-C (mg/dL) | 45.35 ± 10.56 | 45.31 ± 11.30 | 45.55 ± 11.46 | 45.37 ± 11.07 |
| LDL-C (mg/dL) | 127.28 ± 32.35 | 131.00 ± 34.00 | 134.08 ± 32.29 | 130.18 ± 33.22 |
| Total cholesterol (mg/dL) | 196.57 ± 36.24 | 200.19 ± 37.97 | 204.79 ± 36.18 | 199.66 ± 37.16 |
| Triglycerides (mg/dL) | 123.09 ± 91.16 | 124.74 ± 102.03 | 128.07 ± 83.90 | 124.70 ± 95.42 |

HDL-C = high-density lipoprotein cholesterol; LDL-C = low-density lipoprotein cholesterol

*Hp*^2^ was associated with higher total cholesterol, higher LDL-C, and higher odds of T2D regardless of whether BMI was included as a covariate (Table 4). Of the 2,889 participants included in the T2D analysis, 483 people (17%) had diabetes at the time of recruitment. For each copy of the *Hp*^2^ allele, participants had 29% higher odds of T2D (*p* = 0.001) (Table 4). Compared to individuals with either the *Hp*^1^/*Hp*^1^ or *Hp*^1^/*Hp*^2^ genotypes, individuals with the *Hp*^2^/*Hp*^2^ genotype had 52% higher odds of T2D (*p* = 0.002) (Table 4). We did not identify a significant association between *Hp*^2^ and the following traits: fasting glucose, HDL-C, and triglycerides (Table 4).

**Table 4:** *HP* genotype association testing.

| Trait | Model<sup>†</sup> | Base |  |  | BMI-adjusted |  |  |
|  |  | *n*<sup>‡</sup> | Effect (95% CI)<sup>§</sup> | *p* | *n*<sup>‡</sup> | Effect (95% CI)<sup>§</sup> | *p* |
|---|---|---|---|---|---|---|---|
| Quantitative traits, original scale (mg/dL) |  |  |  |  |  |  |  |
| Glucose | Additive | 2,663 | 1.37 (-1.02, 3.76) | 0.261 | 2,649 | 1.34 (-1.05, 3.73) | 0.271 |
|  | Recessive | 2,663 | 1.05 (-3.40, 5.51) | 0.643 | 2,649 | 1.06 (-3.40, 5.52) | 0.641 |
| HDL-C | Additive | 2,858 | 0.07 (-0.53, 0.66) | 0.822 | 2,844 | 0.07 (-0.50, 0.64) | 0.815 |
|  | Recessive | 2,858 | 0.14 (-0.95, 1.23) | 0.801 | 2,844 | 0.08 (-0.98, 1.13) | 0.884 |
| **LDL-C** | **Additive** | **2,823** | **3.39 (1.67, 5.10)** | **1.1×10<sup>-4</sup>** | **2,809** | **3.41 (1.69, 5.12)** | **9.8×10<sup>-5</sup>** |
|  | **Recessive** | **2,823** | **4.86 (1.70, 8.01)** | **0.003** | **2,809** | **4.91 (1.75, 8.06)** | **0.002** |
| **Total cholesterol** | **Additive** | **2,858** | **3.94 (2.05, 5.84)** | **4.5×10<sup>-5</sup>** | **2,844** | **3.99 (2.09, 5.88)** | **3.8×10<sup>-5</sup>** |
|  | **Recessive** | **2,858** | **6.32 (2.84, 9.80)** | **3.7×10<sup>-4</sup>** | **2,844** | **6.41 (2.93, 9.90)** | **3.1×10<sup>-4</sup>** |
| Triglycerides | Additive | 2,858 | 1.02 (0.99, 1.05) | 0.112 | 2,844 | 1.02 (1.00, 1.05) | 0.091 |
|  | Recessive | 2,858 | 1.04 (0.99, 1.09) | 0.100 | 2,844 | 1.05 (1.00, 1.10) | 0.066 |
| Quantitative traits, rank-normalized |  |  |  |  |  |  |  |
| Glucose | Additive | 2,663 | 0.06 (0.003, 0.11) | 0.037 | 2,649 | 0.06 (0.004, 0.11) | 0.035 |
|  | Recessive | 2,663 | 0.05 (-0.05, 0.14) | 0.355 | 2,649 | 0.04 (-0.05, 0.14) | 0.370 |
| HDL-C | Additive | 2,858 | -0.002 (-0.06, 0.05) | 0.948 | 2,844 | -0.002 (-0.05, 0.05) | 0.953 |
|  | Recessive | 2,858 | 0.007 (-0.09, 0.11) | 0.884 | 2,844 | 0.002 (-0.09, 0.10) | 0.970 |
| **LDL-C** | **Additive** | **2,823** | **0.10 (0.05, 0.15)** | **1.0×10<sup>-4</sup>** | **2,809** | **0.10 (0.05, 0.15)** | **9.1×10<sup>-5</sup>** |
|  | **Recessive** | **2,823** | **0.15 (0.06, 0.25)** | **0.002** | **2,809** | **0.15 (0.06, 0.25)** | **0.002** |
| **Total cholesterol** | **Additive** | **2,858** | **0.11 (0.06, 0.16)** | **4.1×10<sup>-5</sup>** | **2,844** | **0.11 (0.06, 0.16)** | **3.3×10<sup>-5</sup>** |
|  | **Recessive** | **2,858** | **0.17 (0.08, 0.27)** | **2.6×10<sup>-4</sup>** | **2,844** | **0.18 (0.08, 0.27)** | **2.1×10<sup>-4</sup>** |
| Triglycerides | Additive | 2,858 | 0.04 (-0.01, 0.10) | 0.090 | 2,844 | 0.05 (-0.00, 0.10) | 0.070 |
|  | Recessive | 2,858 | 0.08 (-0.01, 0.18) | 0.085 | 2,844 | 0.09 (-0.00, 0.18) | 0.055 |
| Binary traits |  |  |  |  |  |  |  |
| **Type 2 diabetes** | **Additive** | **483 / 2,406** | **1.29 (1.10, 1.50)** | **0.001** | **478 / 2,396** | **1.28 (1.09, 1.49)** | **0.002** |
|  | **Recessive** | **483 / 2,406** | **1.52 (1.16, 2.00)** | **0.002** | **478 / 2,396** | **1.51 (1.14, 1.99)** | **0.004** |

<sup>†</sup> Additive models use *Hp*<sup>2</sup> dosage (range: 0–2), whereas recessive models compare the *Hp*<sup>2</sup>/*Hp*<sup>2</sup> genotype to *Hp*<sup>1</sup>/*Hp*<sup>1</sup> and *Hp*<sup>1</sup>/*Hp*<sup>2</sup> genotypes.
<sup>‡</sup> For type 2 diabetes, *n* = cases / controls.
<sup>§</sup> Estimates are β coefficients for quantitative traits and odds ratios for type 2 diabetes. Triglycerides were log-transformed prior to association testing; we exponentiated the β and CI values in the “original scale” models to derive ratios of geometric means.
Statistically significant results are in bold (*p* < 0.00625 for quantitative traits; *p* < 0.0125 for binary traits).
BMI = body mass index; CI = confidence interval; HDL-C = high-density lipoprotein cholesterol; LDL-C = low-density lipoprotein cholesterol

## Discussion

Despite the clinical importance of haptoglobin structural variation for cardiometabolic health, the *HP* SV cannot be readily captured with traditional array or whole genome sequencing and thus remains understudied. We demonstrated that the common *HP* SV alleles, *Hp*^1^ and *Hp*^2^, can be accurately imputed into Samoans with WGS data, even with an ancestrally dissimilar reference panel (HP-1000G). We further demonstrated improved imputation accuracy using a reference panel inclusive of Samoans, HP-SAM-1000G, which was adept at imputing the *HP* SV into Samoans not only with WGS data, but also with array data, which is much sparser. Overall, we estimate the Samoan *Hp*^1^ AF to be 0.60 and the *Hp*^2^ AF to be 0.40, which is similar to previously reported *HP* allele frequencies in Samoans (Booth et al., 1977; Douglas & Staveley, 1960).

The Samoan *Hp*^2^ AF is similar to the *Hp*^2^ allele frequencies reported in other Western Polynesian populations, and somewhat higher than allele frequencies reported in Eastern Polynesian populations. Figure 2 depicts a forest plot of Polynesian *Hp*^2^ AF and their 95% confidence intervals. In Tonga, an island country neighboring Samoa in West Polynesia, a gel electrophoresis study from the 1960s reported an *Hp*^2^ AF of 0.40 (*n* = 200) (Douglas & Staveley, 1960). Previously reported *Hp*^2^ allele frequencies in Eastern Polynesian populations are as follows: in Rarotonga of the Cook Islands, the *Hp*^2^ AF was 0.35 (*n* = 310); in Hawaii, the *Hp*^2^ AF was 0.32 (*n* = 75); in Atiu Island of the Cook Islands, the *Hp*^2^ AF was 0.29 (*n* = 98); on Easter Island, the *Hp*^2^ AF was 0.14 (*n* = 36) (Beckman et al., 1964; Douglas et al., 1966a, 1966b; Douglas & Staveley, 1960; Nagel et al., 1964). We also estimate that the *Hp*^del^ frequency is low in Samoans, as it was only identified in one participant out of 3,119.

**Figure 2:**
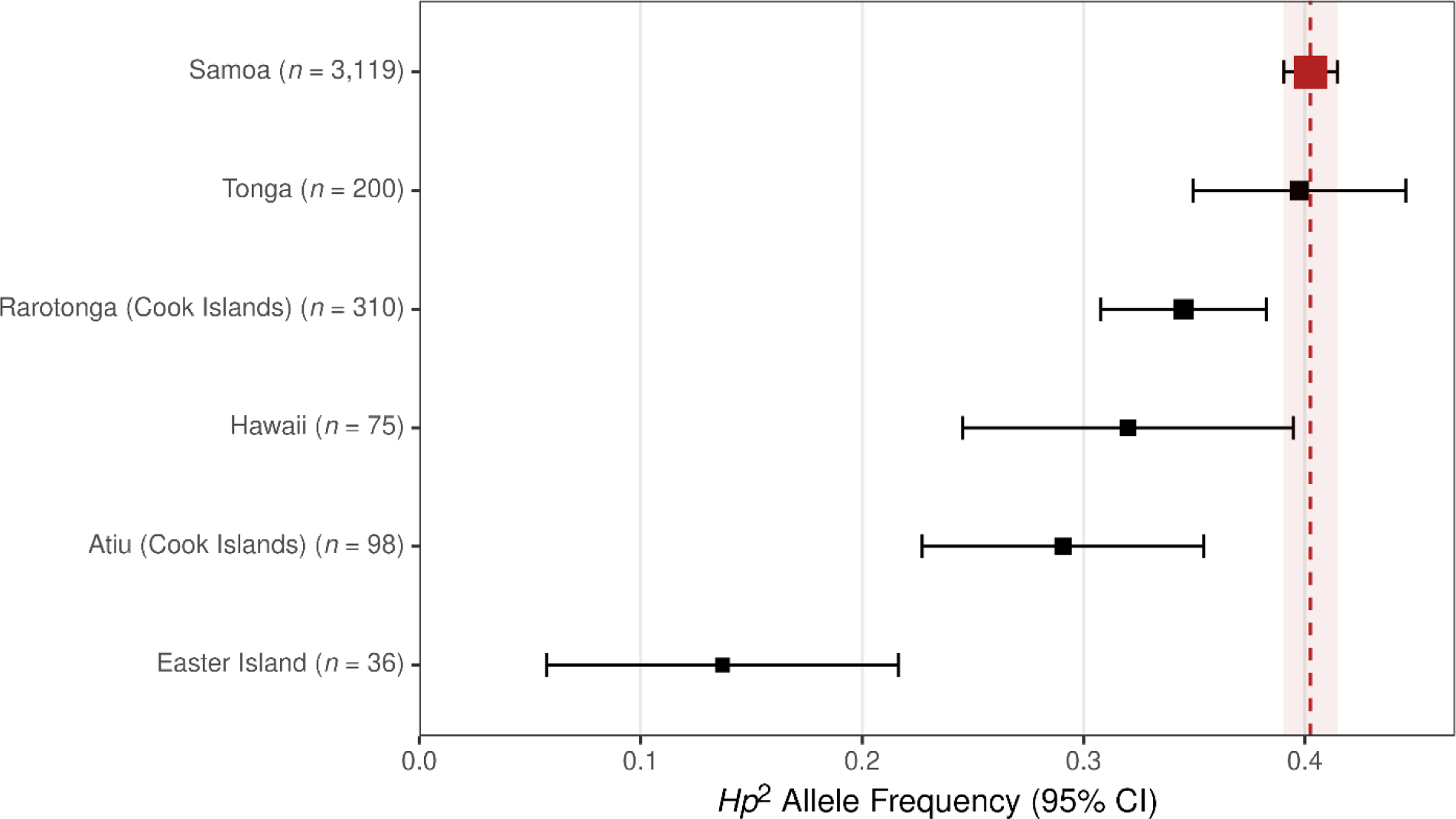
*Hp*^2^ allele frequency in Polynesian populations. Black squares depict each population’s *Hp*^2^ allele frequency (AF), with its size proportional to the sample size. Horizontal bars depict the 95% confidence interval (CI) for each AF. In red, the dashed line is Samoan *Hp*^2^ AF, and the shaded band is its 95% CI.

Importantly, *Hp*^2^ was associated with higher odds of T2D and higher levels of total cholesterol and LDL-C in Samoans, echoing results of similar studies in other populations (Adams et al., 2013; Boettger et al., 2016; Shi et al., 2012; Zheng et al., 2017). Using the recessive model for the *Hp*^2^/*Hp*^2^ genotype, the odds of T2D were similar in Samoans (OR = 1.52; 95% CI = 1.16-2.00) as in Europeans (OR = 1.49; 95% CI = 1.18-1.86) and East Asians (OR = 1.44; 95% CI = 1.143-1.817), with overlapping confidence intervals (Adams et al., 2013; Shi et al., 2012). Because this is a cross-sectional study, we could not assess the odds of cardiovascular events in individuals with T2D and *Hp*^2^/*Hp*^2^ genotype, nor could we assess the impact of vitamin E supplementation on reducing morbidity or mortality, since we did not collect these outcome variables. Targeted genotyping of Samoans with T2D would identify individuals at higher cardiometabolic risk or who many benefit from more aggressive risk modification. Given the accessibility and low cost of vitamin E, *HP* genotyping may be particularly useful in settings where contemporary cardioprotective diabetes therapies may not be available or affordable. However, since vitamin E supplementation might be harmful for individuals without T2D and the *Hp*^2^/*Hp*^2^ genotype, vitamin E supplementation should not be recommended broadly to everyone. Future studies are needed to determine the impact of genotype-guided diagnostic and therapeutic interventions.

These reference panels may be used to impute the common *Hp*^1^ and *Hp*^2^ alleles in other cohorts. Both reference panels may be broadly applied to other cohorts and biobanks with WGS data, such as the All of Us Research Program, TOPMed, and UK BioBank, to further characterize cardiovascular morbidity and mortality risks for individuals with diabetes and the *Hp*^2^/*Hp*^2^ genotype with high power (Denny et al., 2019; Sudlow et al., 2015; Taliun et al., 2021). Researchers may choose to leverage the HP-SAM-1000G panel over the HP-1000G panel for improved haplotype matching in populations with genetic similarity to Samoans, including Pacific Islanders and East Asians, or to otherwise use a panel with more haplotype diversity (Kayser et al., 2008). Importantly, researchers should exercise caution when applying either reference panel to array data, as the target population should be represented in the reference panel to get adequate haplotype matching for imputation.

While both the HP-SAM-1000G and HP-1000G panels are adept at imputing the most common *HP* copy numbers (*Hp*^1^ and *Hp*^2^), neither can impute *Hp* Johnson or *Hp*^del^, as they are not represented in the panels. We were unable to assess whether any participants in this study carry the *Hp* Johnson allele. Few *HP* genotyping methods can detect *Hp* Johnson, which likely contributes to our limited understanding of the functional impact of this variant. In a haptoglobin typing study of 831 Melanesians, Hill et al. identified three individuals from Vanuatu carrying the *Hp* Johnson triplication allele; because Polynesians have some genetic similarity with Melanesians, it is possible that this allele could be present in Samoans at a low frequency as well (Hill et al., 1986; Kayser et al., 2008). Although we determined that one individual in this study carries the *Hp*^del^ allele, we did not include them in the HP-SAM-1000G panel because we did not directly genotype their other *HP* allele, and because we previously found that no other participants from this 2010 cohort carry this variant. Individuals homozygous for *Hp*^del^ can have adverse reactions to blood transfusions due to their production of anti-Hp antibodies, warranting further study of this variant and underscoring the importance of its inclusion in *HP* studies (Soejima & Koda, 2024). As such, future studies may adapt these reference panels to include *Hp*^del^ and/or *Hp* Johnson for imputation. For imputation of the *Hp*^del^ allele specifically, this variant is included in our genome-wide, SV and SNV, Samoan-specific reference panel available in dbGaP at accession phs000914.v2.p1.

Since Boettger et al. did not list a position for the *HP* SV in their reference panels and since *Hp*^2^ contains a duplication of exons 3 and 4, we decided to use the position chr16:72057479 in hg38, which is near the beginning of intron 4. However, upon closer examination of Boettger et al.’s supplementary material and other published papers on *HP* genotyping, it is apparent that the duplication breakpoint is further downstream in intron 4 (Boettger et al., 2016; Koch et al., 2002; Soejima & Koda, 2008). Supplementary Table 1 of Boettger et al.’s paper lists the *Hp*^2^ breakpoint between chr16:72092029-72092034 in hg19, which is chr16:72058130-72058135 when lifted over to hg38 (Boettger et al., 2016). So, shifting the *HP* start position ∼650 bp downstream in an updated reference panel might be a more precise estimate of its genomic location. However, it is unlikely that this position impacted the quality of imputation, as our 99 iterations of leave-one-out testing were extremely accurate.

In conclusion, this study demonstrates that the clinically relevant, common *Hp*^1^ and *Hp*^2^ alleles can be imputed accurately, enabling further study of this variant in existing short-read genotype data. This study further emphasizes the need for population representation in reference panels, as imputation with an array scaffold was insufficient without Samoan representation but performed well once Samoans were included in the reference panel.

## Data and Code Availability

The Samoan participants’ whole genome sequencing and array data are available on dbGaP (accession numbers: phs000972.v6.p1 and phs000914.v2.p1). Upon publication, the HP-SAM-1000G reference panel will become available in dbGaP (accession number: phs000914.v2.p1). Code used for reference panel creation and imputation are available on GitHub: https://github.com/Lspor/haptoglobin. The HP-1000G panel can be recreated either from the HP-SAM-1000G panel or via the code on GitHub in conjunction with WGS data available through TOPMed.

## Data Availability

https://dbgap.ncbi.nlm.nih.gov/study/phs000972.v6.p1/#study

https://dbgap.ncbi.nlm.nih.gov/study/phs000914.v1.p1/#study

https://github.com/Lspor/haptoglobin

## Acknowledgements

We would like to thank the Samoan participants of the study, local village authorities, and the many Samoan and other field workers over the years. We acknowledge the Samoan Ministry of Health, the Samoa Bureau of Statistics, and the Samoan Ministry of Women, Community and Social Development for their support of this research. We give particular thanks to two research assistants, Melania Selu and Vaimoana Lupematisila, who contributed to the 2010 recruitment and continue to assist us in our work in Samoa.

This work was funded by the National Institutes of Health grants R01HL093093 (STM), R01HL133040 (RLM), and P30ES006096 (S Pinney).

Molecular data for the Trans-Omics in Precision Medicine (TOPMed) program was supported by the National Heart, Lung, and Blood Institute (NHLBI). Genome Sequencing for NHLBI TOPMed: Samoan (phs000972.v6.p1) was performed at New York Genome Center Genomics (HHSN268201500016C) and Northwest Genomics Center (HHSN268201100037C). Core support including centralized genomic read mapping and genotype calling, along with variant quality metrics and filtering were provided by the TOPMed Informatics Research Center (3R01HL117626-02S1; contract HHSN268201800002I). Core support including phenotype harmonization, data management, sample-identity QC, and general program coordination was provided by the TOPMed Data Coordinating Center (R01HL120393; U01HL120393; contract HHSN268201800001I). We gratefully acknowledge the studies and participants who provided biological samples and data for TOPMed.

Lastly, we would like to thank Dr. Yoshiro Koda for sharing his insight and friendly discussion regarding the *Hp*^del^ allele.

