## Supplementary material for "Accurate imputation of a clinically relevant haptoglobin structural variant from existing whole genome sequencing and array data": Table S1

Table S1: Imputed *HP* genotypes for 99 validated Samoans

|  |  | HP-1000G | | HP-SAM-1000G^†^ | |
| --- | --- | --- | --- | --- | --- |
| TaqMan PCR Genotype | Imputed Genotype | Array | WGS | Array | WGS |
| *Hp*^1^/*Hp*^1^ | *Hp*^1^/*Hp*^1^ | 16 | 43 | 44 | 45 |
|  | *Hp*^1^/*Hp*^2^ | 21 | 2 | 1 | 0 |
|  | *Hp*^2^/*Hp*^2^ | 8 | 0 | 0 | 0 |
| *Hp*^1^/*Hp*^2^ | *Hp*^1^/*Hp*^1^ | 0 | 1 | 2 | 0 |
|  | *Hp*^1^/*Hp*^2^ | 28 | 40 | 39 | 41 |
|  | *Hp*^2^/*Hp*^2^ | 13 | 0 | 0 | 0 |
| *Hp*^2^/*Hp*^2^ | *Hp*^1^/*Hp*^1^ | 0 | 0 | 0 | 0 |
|  | *Hp*^1^/*Hp*^2^ | 3 | 0 | 3 | 0 |
|  | *Hp*^2^/*Hp*^2^ | 10 | 13 | 10 | 13 |
| ^†^ Results from leave-one-out testing.  PCR = polymerase chain reaction; WGS = whole genome sequencing | | | | | |
